# Learning panoramic anatomy from CBCT: simulation and domain randomization for zero- and few-shot segmentation of dental panoramic radiographs

**DOI:** 10.64898/2026.12.04.26369679

**Authors:** Dipesh Tripathi, Kshitiz Dhakal

## Abstract

Panoramic radiographs are the most common dental imaging examination, but pixel-level annotation is costly, and a 2D label cannot show whether two overlapping structures touch in 3D. We ask how well segmentation models trained only on panoramics simulated from labelled cone-beam CT (CBCT) transfer to real panoramics. We built a simulator of rotational panoramic imaging, applied it to 532 ToothFairy3 volumes, and projected their labels into overlapping masks for teeth, pulp, canals, sinus and restorations, with domain randomization of acquisition and image formation. Trained on renders alone, a U-Net segments and numbers teeth on real panoramics from two sources (DENTEX: teeth Dice 0.755, 90% of detected teeth correctly numbered; Tufts: 0.770 and 93%) and segments the mandible (Dice 0.89; trivial 0.71, supervised in-domain 0.91); without randomization, transfer fails. Fine-tuned on four real images, it matches real-only training, with or without self- or semi-supervised use of unlabelled images, on about ten times as many labels; this advantage disappears at about 100 labelled images. A paired per-factor ablation shows that randomizing image noise and processing governs transfer, and a simpler curved-slab projection with the same randomization transfers equally well zero-shot: what matters is randomizing the image formation, not modelling the rotational geometry. Randomized simulation outperforms CycleGAN translation in either direction, which altered the anatomy. Finally, a classifier trained only on third-molar–canal contact labels computed from CBCT learns a weak contact signal on real crops (AUC 0.60), below expert radiographic signs; with 44 or more real crops, real-only training is as good.

## 1. Introduction

The panoramic radiograph, or orthopantomogram, is the standard first-line image in dentistry. A single low-dose exposure shows both dental arches, the mandible, the inferior alveolar canals (IAC) and the lower maxillary sinuses. It is used to plan extractions and implants, find caries and periapical disease, and assess the relation between an impacted third molar and the IAC before surgery [1]. Deep learning on panoramics has advanced quickly for tooth detection and numbering [2, 3], diagnosis [4], and segmentation of the canal and other structures [5, 6, 7]. But these methods depend on pixel-level labels drawn by dentists on 2D images. Such labels are expensive and inconsistent between datasets. For thin or low-contrast structures such as the canal, pulp and sinus floor, they are also hard to draw at all. Public panoramic datasets therefore mostly label teeth. We found no public expert segmentations of the sinus, pulp or incisive canal on panoramics.

A panoramic image also has a problem that annotation cannot fix. It is a curved, blurred projection, so structures at different depths overlap. Whether a third-molar root actually touches the IAC is the question that decides the risk of nerve injury during extraction, and it cannot be read reliably from the panoramic itself. The classical radiographic signs of Rood and Shehab [8] are only moderately predictive. Studies that use CBCT as the reference standard report that both clinicians and convolutional networks find the task hard on panoramics [9, 10, 11]. A 2D label drawn on the panoramic cannot carry the 3D truth.

Cone-beam CT offers both things the panoramic lacks. Public CBCT datasets now come with dense voxel labels: ToothFairy3 provides 532 volumes with 77 classes, including every tooth, its pulp, both IACs and the incisive canals [12, 13]. If a realistic panoramic can be simulated from such a volume, every label can be projected exactly, overlaps included, and 3D relations such as root–canal contact can be computed directly. This is the logic of in-silico training. SyntheX showed that realistic simulation from CT can replace real training data for X-ray analysis [14]. Domain randomization makes models robust to the remaining gap by varying the simulator widely [15, 16]. In dentistry, simulated panoramics from CBCT have so far been used mainly as an intermediate for 3D reconstruction [17, 18, 19, 20], or as pretraining data for tooth segmentation [21]. How far a panoramic simulator alone can carry multi-structure segmentation and 3D-relation prediction on real images, and which parts of the simulation matter, has not been tested.

This paper addresses that question. Our contributions are:

1. **A rotational panoramic simulator over ToothFairy3.** It models the narrow-beam acquisition, including the focal trough, blur outside it, ghosts and the spine shadow, and projects overlapping multi-label masks for 32 teeth by FDI number, pulp, both IACs, incisive canals, the maxillary sinus, the jaws, crowns, bridges and implants. Public real labels exist for the teeth, the canal and the mandible, so these are validated on real images; the other structures are evaluated on held-out synthetic data only.
2. **Panoramic-specific domain randomization with a paired per-factor ablation.** Nine factor groups are switched off one at a time with all other random draws held fixed, over three seeds. Follow-up experiments retune the most influential ranges.
3. **A sim-to-real evaluation on real panoramics.** It covers zero-shot transfer to DENTEX and to two external test sets (Tufts and a mandible set), and few-shot fine-tuning against real-only training at 1–100% of the labels, with and without the unlabelled real images (contrastive pretraining or a mean teacher). Baselines are a no-randomization model, a curved-slab simulator with the same randomization, and CycleGAN translation in both directions, as in NeBLa [18].
4. **A preliminary 3D-relation head.** It predicts true third-molar–IAC contact from the 2D image alone, trained with contact labels computed automatically from each CBCT and tested on real CONTACT crops with CBCT-confirmed labels. We report it as a first, preliminary result: the signal is weak and starts from a single crop model.

The main findings are as follows. First, a model trained on simulation alone segments and numbers teeth on real panoramics from two sources and segments the mandible. With a handful of real labels it matches real-only training that uses about ten times more, although the advantage disappears once about 100 labelled images are available. Randomization is what makes this work: unrandomized simulation does not transfer. Second, randomizing the image formation (noise and vendor processing) dominates transfer, and a simpler curved-slab projection with the same randomization transfers equally well zero-shot. Modelling the rotational geometry is therefore not what makes simulation transfer; it gives only a slightly better starting point for fine-tuning, and the geometry factors affect tooth identity by small amounts. Third, randomized simulation preserves label correctness, whereas unpaired translation does not. Fourth, a contact signal learned from CBCT geometry alone, without any real contact label, transfers weakly to real images; it is a useful starting point only when few real contact labels exist.

## 2. Related work

### 2.1. Deep learning on panoramic radiographs

Early work detected and numbered teeth with two-stage detectors [2] and segmented them with Mask R-CNN [3], often on private data. Public benchmarks followed. The Tufts Dental Database provides 1,000 panoramics with expert tooth and abnormality labels [22]. DENTEX, a MICCAI 2023 challenge, provides hierarchically labelled quadrants, FDI enumeration and diagnoses, plus a large unlabelled pool [4]. Non-tooth anatomy has received less attention and smaller datasets. Vinayahalingam et al. [5] segmented third molars and the IAC on 81 panoramics. Cha et al. [6] performed panoptic segmentation of the sinus, jaws, canal, teeth and implants on 51 images. Aung et al. [7] studied canal segmentation across devices. All of these rely on 2D expert labels drawn on the radiograph. Our work instead derives labels from CBCT and needs no 2D annotation for training.

### 2.2. Third-molar–canal relation

Rood and Shehab [8] described radiographic signs on panoramics, such as darkening of the root, interruption of the canal’s white line and diversion of the canal, that are associated with nerve injury. CBCT is the reference standard for actual contact. Several deep-learning studies classify the relation directly from panoramic crops using CBCT-derived labels [9, 10], with accuracies around 0.7–0.8 on held-out data. The CONTACT dataset [11] is the first public panoramic dataset of this kind. It has 1,478 third-molar–canal pairs from 1,010 patients, semantic masks, expert-scored radiographic features and CBCT-confirmed contact labels. Its authors report that learned models and clinicians alike find the “overlap without contact” case hardest. All prior approaches learn contact from real labelled panoramics. We learn it from CBCT geometry alone and use CONTACT only for testing and few-shot experiments.

### 2.3. Simulated X-rays and sim-to-real transfer

Digitally reconstructed radiographs (DRRs) from CT have long been used in registration. DeepDRR added realistic material decomposition, scatter and noise, and showed that models trained on such DRRs transfer to real fluoroscopy, while models trained on naive DRRs do not [23, 24]. DiffDRR made DRR rendering differentiable [25]. SyntheX scaled this idea and found that realistic simulation combined with strong domain randomization can match or exceed real-data training for hip imaging, surgical tools and COVID-19 lesions [14]. AnyCXR applies multi-stage randomization to chest X-ray anatomy at arbitrary projection angles [26]. Domain randomization itself originates in robotics [15]. In medical imaging, SynthSeg showed that fully randomizing contrast and resolution yields brain-MRI segmentation that works on any contrast [16]. Panoramic imaging differs from these settings because the image is not a single projection. A narrow beam rotates around the patient while the detector moves, so a curved layer is sharp and everything else is smeared. This geometry produces the characteristic blur, ghosts and spine shadow of a panoramic. To our knowledge, neither the effect of randomizing it nor whether modelling it matters for transfer has been measured.

### 2.4. Simulated panoramics from CBCT

Simulated panoramics have mostly served 3D reconstruction from a single panoramic. Oral-3D [17] and X2Teeth [27] reconstruct bone or teeth from CBCT-derived panoramics. PX2Tooth [28] reconstructs tooth point clouds and builds paired data by resampling CBCT along the dental arch. NeBLa [18] simulates panoramics with Beer–Lambert attenuation along rays following panoramic rotation (SimPX). At test time it translates real panoramics into the simulated style with a learned translation module. X-Splat [19] and HyDAR-Pano3D [20] train on simulated panoramic–CBCT pairs; X-Splat uses SimPX-style rendering on ToothFairy data. For 2D analysis, PXseg [21] pretrains tooth segmentation and numbering on CBCT-derived panoramics and then trains on real labelled images, reporting a 4.6% gain in tooth Dice over no pretraining. These works either target teeth only, depend on real labels or a translation step at test time, or do not model the panoramic blur and ghosting. Our no-randomization baseline (Section 4) approximates PXseg-style pretraining within our pipeline, and our curved-slab baseline an arch-resampling projection like that of PX2Tooth. None studies which simulation factors matter. Our simulator models the rotational time-delay integration geometry explicitly, and we test whether that matters. We evaluate zero-shot transfer for many structures at once and ablate each factor.

### 2.5. Unpaired image translation

An alternative to making the simulator realistic is to make its images look real afterwards, with unpaired translation such as CycleGAN [29]. Translation can close the appearance gap, but distribution-matching losses are known to add or remove image content when the content statistics of the two domains differ [30]. Labels attached to the source image then no longer match the translated one. We compare against this approach directly.

## 3. Methods

### 3.1. Data

**ToothFairy3** [12] contains 532 CBCT volumes at 0.3 mm isotropic resolution in Hounsfield units (HU), with voxel labels for 77 classes. These include the jaws, every tooth by FDI number, each tooth’s pulp, both IACs, the incisive and lingual canals, the maxillary sinuses, and crowns, bridges and implants. The volumes come in three sets: A (417 volumes, mostly mandible-centred field of view), B (63, full face) and C (52, a different scanner). The voxel data are stored in RPI order although the header states LPS. We verified this with anatomical tests on all 532 label volumes and correct it in memory. The officially distributed reorientation script yields an upside-down, front-to-back mirrored volume, so we did not use it. Upper-jaw structures are present mainly in Set B: the maxillary sinus appears in about 50 volumes and the upper jawbone in 43% of them. Each volume carries per-channel “annotated” flags and a field-of-view mask, so the loss ignores structures that a volume does not contain. We report the orientation issue, and the DENTEX duplicates below, so that other users of these datasets can avoid them. We split the volumes once into 374 training, 53 validation and 105 test volumes, stratified by set, metal and third-molar presence.

**DENTEX** [4] supplies real panoramics with FDI-enumerated tooth polygons, plus 2,098 unlabelled images. The same radiograph appears under different file names across and within its subsets. We grouped exact duplicates with a 2048-bit difference hash and made all splits over duplicate groups. This gives a few-shot training pool of 384 labelled images, 62 validation images and a test set. Evaluation uses one image per duplicate group among the test images that have tooth polygons: 187 images.

**CONTACT** [11] provides 1,478 third-molar region crops from 1,010 patients, at 227 × 227 pixels, with molar and canal masks, six expert-scored radiographic signs and a CBCT-confirmed contact label. Each crop belongs to one of three groups: (1) overlap with contact, (2) no overlap and no contact, (3) overlap without contact. We keep the official test set of 444 crops (330 / 34 / 80 by group) and hold out 15% of the official training set as validation (878 training, 156 validation crops). The release has no patient identifiers, so the training and validation crops may share patients. The test set is unaffected.

Two further real datasets serve only as external tests; no model is trained, tuned or selected on them. **Tufts** [22] contains 1,000 panoramics from a different source than DENTEX, with tooth masks that follow the tooth contours and per-tooth polygons in Universal numbering. We map Universal to FDI numbers and evaluate the 886 images that contain permanent teeth only. We excluded 32 edentulous images and 82 with primary teeth, for which the model has no channels. The **mandible set** of Abdi and Kasaei [31, 32] contains 116 panoramics in which two dentists each segmented the mandible. Both are evaluated with exactly the DENTEX protocol: the same fixed framing crop, intensity normalisation and canvas, with the ground truth cropped and resized identically. Condyles and rami outside the crop are therefore not scored. As a supervised reference for the mandible, we train on the Abdi set itself with five-fold cross-validation (fixed folds; every image is tested once). Each fold trains a single-output U-Net on the labels of the first dentist, using either all ∼93 training images of the other four folds or 5 of them, starting either from ImageNet or from our zero-shot model (seed *s* for training seed *s*, three seeds). All runs use the same schedule (AdamW, learning rate 10*^−^*^3^, 3,000 steps, batch 8, random crops, flips and intensity jitter) and keep the last checkpoint, so nothing is selected on the test fold. Dice is measured as for the zero-shot models.

All datasets are used under their non-commercial research licences or data-use agreements.

### 3.2. Rotational panoramic simulator

A panoramic unit rotates a narrow vertical slit beam and a detector around the patient. The detector moves past the slit at a speed matched to the beam’s sweep along the arch. Points on a curved focal layer, the focal trough, project to the same detector location throughout the exposure and are sharp. Points in front of or behind it drift across the detector and are blurred horizontally. Structures on the far side of the head, such as the opposite ramus and the spine, are smeared into ghost images. We simulate this time-delay integration (TDI) process directly (Fig. 1).

**Figure 1:**
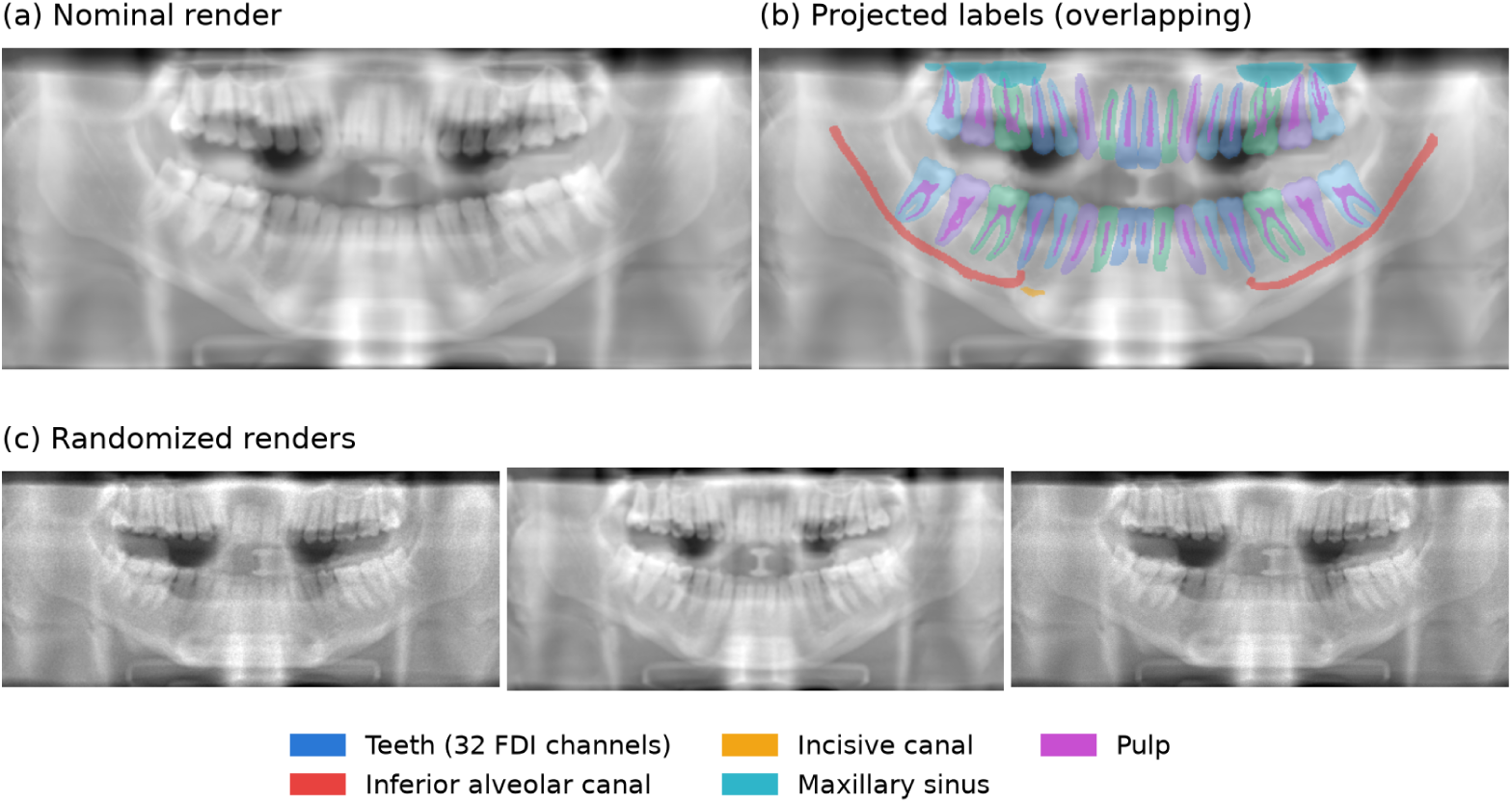
The simulator on one ToothFairy3 volume (Set B). (a) Nominal render. (b) The same render with its projected labels; channels are projected independently, so teeth, pulp, canals and sinus overlap where they do in projection. (c) Randomized training renders of the same volume: geometry and volume factors are fixed when a render is made, and the image-level factors are drawn as in training.

#### Arch curve

For each volume we fit the focal-trough centre curve in polar form *ρ*(*θ*) around a centre inside the mandibular U. At every 2*^◦^* direction, the radius is the middle of the combined 5th–95th-percentile radial range of the teeth and canal voxels; where neither exists, we use the mandibular body. The curve is smoothed over *θ* (Gaussian, *σ* = 6*^◦^*) and extended 10 mm at each end. An earlier fit to the teeth alone ended too early in partially edentulous jaws and cut off the posterior canal in 125 of 532 volumes. The combined fit keeps 100% of the canal within ±12 mm of the curve in 531 volumes, and at least 99.3% of the tooth voxels in every volume. For edentulous volumes, the arch is fitted to the alveolar ridge.

#### Beam geometry

Time is parametrised by arc length *s* along the arch, in steps of 0.3 mm. At each step the central ray passes through the arch point *A*(*s*), tilted upward by 5*^◦^*. The source lies 400 mm behind the trough and the detector 100 mm in front, for a magnification of *M* = 1.25. A 6 mm slit is modelled by casting one ray per slit pixel. The rotation centre for each step is set from the local radius of curvature of the arch, clipped to [15, 80] mm and pulled toward the arch normal. This keeps the beams nearly perpendicular to the arch at the incisors and premolars, and oblique through the molar region as in real units. The detector advances by *M* cos *δ* per step, where *δ* is the beam obliquity, so that points on the trough stay fixed on the detector. The result is a narrow trough anteriorly and a wide one posteriorly. We checked this with a bead phantom: beads inside the trough render 0.9–1.2 mm wide at all heights, off-trough beads blur and drift as expected, and the far side produces ghosts.

#### Attenuation and image formation

Volumes are converted to linear attenuation *µ* = *µ*_water_(1 + HU*/*1000), clipped at zero, with *µ*_water_ = 0.02 mm^−1^ nominally. Rays are sampled through the volume with trilinear interpolation on the GPU. The detector records the transmission *T* = exp(− ∫ *µ* d*s*), averaged over the exposure. The image is − log *T* , and the raw mean transmission is stored so that noise and processing can be applied later. Rendering takes about 5 s per image on a V100 GPU.

#### Label projection

For each detector pixel and channel, we record whether the ray hits the structure within a depth window around the focal point, for at least 50% of the exposure. Using the depth window rather than the whole ray keeps far-side structures such as the opposite canal out of the masks. Channels are projected independently, so overlaps are preserved: a tooth and the canal it overlaps are both labelled at the same pixel. We project 43 channels: 11 structure channels (teeth union, pulp, left and right IAC, incisive canals, sinus, crown, bridge, implant, mandible, maxilla) and 32 FDI tooth channels. Panoramics are cropped vertically from the top of the field of view to the lower border of the mandible plus 8 mm, which removes most of the CBCT chin rest. The images are resampled to a 256 × 640 canvas at 0.3 mm per pixel.

### 3.3. Domain randomization

Every randomization factor has a nominal value, used for the validation and test renders, and a sampling range for training. The factors act at three levels (Table 1). *Volume factors* change the attenuation before projection: tissue contrast, spine density, and metal density (restoration labels scaled by a factor). *Geometry factors* change the acquisition: trough width (a scale on the rotation radius), slit width (blur outside the trough), ghost weight (the far-side contribution), and arch-curve jitter (shift, rotation, scale and head tilt). *Image factors* are applied on the fly during training: Poisson photon noise, Gaussian read noise and detector blur, and vendor-style processing (large-kernel background subtraction, unsharp masking, gamma).

**Table 1:** Randomization factors. Geometry and volume factors are fixed when a render is made; image factors are drawn again for every training sample. U = uniform, log-U = log-uniform.

| Factor | Level | Parameters (nominal → training range) |
|---|---|---|
| Trough width | geometry | rotation-radius scale 1 → log-U(0.7, 1.6) |
| Blur outside trough | geometry | slit width 6 → U(3, 10) mm |
| Ghosts | geometry | far-side weight 1 → U(0.4, 1.3) |
| Arch jitter | geometry | AP shift ±4 mm, lateral ±2 mm, rotation ±4°, scale ±5%, tilt 5° → U(0°, 10°) |
| Spine | volume | spine attenuation scale 1 → U(0.3, 1.6) |
| Metal | volume | restoration attenuation scale 1 → log-U(1, 3) |
| Contrast | volume | *μ*<sub>water</sub> 0.02 → U(0.016, 0.026) mm<sup>−1</sup>; bone contrast 1 → U(0.75, 1.3) |
| Noise | image | photons ∞ → log-U(2 · 10<sup>3</sup>, 5 · 10<sup>4</sup>); read noise ≤ 1%; PSF *σ* ≤ 0.4 mm |
| Processing | image | background *σ* 12 → U(6, 25) mm, amount 0.85 → U(0.6, 0.95); unsharp ≤ 1; *γ* → log-U(0.7, 1.4) |

For each training volume we render a nominal image (v0) and eight randomized variants (v1–v8), giving 3,843 training and validation renders. Random draws come from a generator seeded per volume and variant, and every sampler is always drawn, even when its factor is switched off. Switching a factor off therefore changes only that factor; all other parameters of the render stay identical. This allows a *paired* ablation: each ablated render set differs from the reference only in the removed factor.

### 3.4. Segmentation model and training

We use a U-Net [33] with a ResNet-34 encoder [34] initialised from ImageNet, one input channel and 43 sigmoid outputs. Channels overlap, so each is a separate binary problem. For the same reason we did not use nnU-Net [35], which assumes one label per pixel. The loss is per-pixel binary cross-entropy plus a per-image, per-channel soft Dice term. Both are restricted to pixels where the channel’s label is valid, according to the field of view and the annotated flags, and Dice applies only where the structure is present. On real DENTEX images, only the teeth union and the 32 FDI channels are supervised.

Augmentation consists of a random crop of 80–100% of the image and a horizontal flip. The flip swaps left and right channels: the canals, and FDI quadrants 1↔2 and 3↔4. Real images are framed with one fixed relative crop, derived from tooth extents in the few-shot training pool, so that they match the synthetic canvas. This is the only use of real labels in the zero-shot setting: the polygon extents of the 384 pool images set one crop box, which is applied unchanged to every real image. We train with AdamW (learning rate 10*^−^*^3^, weight decay 10*^−^*^4^), a one-cycle schedule, batch size 16 and mixed precision, for 60 epochs on one V100 GPU (about 2.3 hours). For the zero-shot model, the checkpoint is selected on the mean Dice over synthetic validation renders only. Real images are never used for training or selection.

### 3.5. Third-molar crops and the contact head

CONTACT provides crops, not whole panoramics, so we train a crop model on matching synthetic crops. From the projected masks we locate each lower third molar (FDI 38 or 48) and the canal on the same side, and cut a square crop of 75 pixels (about 22.5 mm) around the molar–canal junction. This size matches the third-molar extent in CONTACT, about 172 × 140 pixels of 227. During training the crop scale is jittered by ×0.8–1.25 and the position by ±12%, with random flips. The model has two channels, molar and canal, and is initialised from the panoramic model: its molar head is the mean of the tooth-38 and tooth-48 weights, and its canal head the mean of the two canal heads. Synthetic crops come from 0.3 mm renders and are softer than CONTACT’s crops. For evaluation we therefore downsample each real crop to the synthetic resolution and resize it back (matched resolution).

#### 3D contact labels

For every lower third molar in ToothFairy3 we compute the minimum Euclidean distance between the tooth and the canal label on the same side, using a Euclidean distance transform with the true voxel spacing within a 15 mm margin. We define contact a priori as the labels touching, including diagonally: a distance of at most 0.52 mm, or *√*3 times the 0.3 mm voxel size. Of 583 lower third molars, 195 (33%) are in contact: 411 / 58 / 114 molars in the training, validation and test volumes. No manual labelling is involved.

#### Contact head

A classification head on the encoder bottleneck (global pooling, dropout 0.2, one logit) is trained with binary cross-entropy on these labels, alongside the segmentation loss (weight 0.5). The model is initialised from the crop model and selected on synthetic validation contact AUC. As a no-learning baseline, we also read contact from the predicted 2D molar–canal overlap fraction, which is the information a panoramic shows directly.

## 4. Experimental setup

### Zero-shot

The simulation-only model is evaluated on the 187 DENTEX test images and on nominal renders of the 105 held-out ToothFairy3 test volumes.

### No-randomization baseline

To isolate the effect of randomization, we train the same model on the nominal renders only (v0 of each training volume, no image-level randomization), for the same number of optimisation steps as the main model and with the same selection rule, using three seeds. This is the closest analogue within our pipeline to pretraining on unrandomized CBCT-derived panoramics, as in PXseg [21].

### Curved-slab simulator baseline

To test whether the rotational TDI model matters, we replace it with the simpler projection of arch-resampling pipelines such as PX2Tooth [28]: straight rays along the arch normal, one detector column per arch position, and attenuation integrated over a slab of half-width *h* centred on the arch curve. There is no slit blur and no oblique beam, and the far-side jaw and the spine lie outside the slab, so there are no ghosts or spine shadow. During training *h* is drawn from U(5, 15) mm (nominal 10 mm), taking the place of the trough-width, out-of-trough-blur and ghost factors, which do not exist in this geometry. The remaining factors (contrast, metal, arch jitter, noise and processing) are randomized as in Table 1, with the same per-volume random draws, so the two render sets differ only in the projection model. Labels use the same per-structure depth windows, truncated to the slab. The slab model is trained with the zero-shot schedule and three seeds, and each of them is fine-tuned with the few-shot schedule.

### In-domain self-supervised baseline

Real-only training could also use the unlabelled real images. We pretrain the ResNet-34 encoder, starting from ImageNet, with SimCLR [36] on the 2,098 unlabelled DENTEX panoramics, which share no duplicate group with the test set, for 400 epochs (batch 128, temperature 0.2, two 224 × 224 views per image with random resized crops, flips, intensity, blur and noise augmentation). The decoder is then initialised freshly, as for ImageNet, and the network is trained with the tuned real-only recipe.

### Semi-supervised baseline

A mean teacher [37] uses the same unlabelled images during training rather than before it. The student is trained with the tuned real-only recipe; in addition, each step draws a batch of unlabelled images, perturbs it twice (contrast, brightness, gamma and Gaussian noise), and penalises the mean squared difference between the student’s and the teacher’s teeth and FDI probabilities (weight 0.1, sigmoid ramp-up over the first 40% of steps). The teacher is an exponential moving average of the student (decay 0.99); it is validated, selected and tested.

### Few-shot

Each arm uses 1, 5, 10, 25, 50 or 100% of the 384-image pool (4 to 384 images), with three seeds that change the image subset and the training run, and selects checkpoints on the 62 real validation images. The mean teacher, and the repeated initialisations below, were run at 1, 10, 25 and 100%. *Sim→real* fine-tunes the zero-shot model (seed 0) with learning rate 3 · 10*^−^*^4^ for 40 epochs. *No-randomization sim→real* fine-tunes the no-randomization model (seed 0) with the same schedule. *Real-only* trains the same network from ImageNet initialisation. A model trained from ImageNet needs a longer schedule than one being fine-tuned: with the fine-tuning schedule, real-only per-tooth Dice was still rising at the last epoch. We therefore tuned the real-only arm separately (learning rate 10*^−^*^3^, 120 epochs, validation every third epoch), and report only this tuned baseline. To check that the comparison does not favour real-only by giving it three times the training, we also trained the sim→real arm for 120 epochs. FDI Dice changed by at most 0.006 and numbering accuracy by at most 0.002 at any budget, and the selected checkpoints came early in both schedules (Table S4). We therefore report the 40-epoch schedule. The sim→real and slab arms start from one zero-shot model each, seed 0. To separate the effect of the simulator from that of the particular starting model, we repeated both arms from the zero-shot models of seeds 1 and 2, giving three initialisations × three fine-tuning seeds per budget. Every DENTEX few-shot model is also tested, without any change, on the 886 Tufts images, which measures how each arm generalises to a second source and a different annotation style.

### Paired ablation

The reference uses variants v1–v4 of every training volume with all factors on, trained for 40 epochs. Each ablation run replaces these with the paired render set in which one factor is at its nominal value; for the image-level factors, the factor is simply not applied. Each configuration is trained with three seeds and compared with the reference trained with the same seed.

### CycleGAN baseline

Following the NeBLa strategy of bridging appearance by learned translation, we train a standard CycleGAN [29] (ResNet-9 generator, 70 × 70 PatchGAN, least-squares loss, cycle weight 10, identity weight 0.5) for 40,000 iterations between nominal synthetic renders and the 2,098 unlabelled DENTEX images, none of which shares a duplicate group with the test set. We then train the segmentation model, with the zero-shot schedule, on synthetic renders passed through the frozen generator together with their original masks. We do this both without and with our image-level randomization, and train three CycleGANs (seeds 0–2), each followed by its own segmentation model. NeBLa [18] applies the translation in the other direction, mapping real panoramics into the simulator’s style at test time. We test this too: every real test image is passed through the reverse generator of each CycleGAN and segmented by the zero-shot models, with and without randomization (3 models × 3 translators per arm).

### CONTACT

Zero-shot crop and contact models are tested on the 444 official test crops. For few-shot contact, we compare fine-tuning the contact model with training from ImageNet on 1–100% of the 878 training crops (masks and contact labels), with three seeds and selection on validation contact AUC. Both arms use the same schedule (learning rate 10*^−^*^3^, 90 epochs, validation every third epoch), so they differ only in initialisation. We first ran both with the shorter fine-tuning schedule (learning rate 3 · 10^−4^, 30 epochs). That undertrained the real-only arm (canal Dice 0.03 to 0.14 lower, contact AUC 0.05 lower with all crops). For sim→real, the longer schedule mattered only together with the higher learning rate (Table S4). On validation, the three sim→real schedules were indistinguishable (contact AUC within 0.013 at every budget), so we fixed the schedule by matching the real-only arm rather than by test performance.

### Metrics

On DENTEX we report Dice of the teeth union and mean Dice over the FDI channels present in the ground truth. DENTEX polygons are coarse: straight-edged, and including the gaps between teeth. We therefore also report three boundary-insensitive tooth-level measures. A ground-truth tooth counts as *detected* if at least 50% of its polygon is covered by predicted tooth pixels. *Numbering accuracy* is the fraction of detected teeth whose largest-overlap predicted FDI channel is correct. *Presence F1* measures, per FDI number, whether a tooth is predicted (area ≥ 300 pixels) when present. On CONTACT we report molar and canal Dice, and the AUC of contact (group 1 vs. groups 2 + 3), overall and for the hard comparison of group 1 vs. 3. Confidence intervals for single models are 95% percentile bootstraps over test images (2,000 resamples). Comparisons between arms use a paired hierarchical bootstrap (10,000 draws): each draw resamples the training seeds of each arm and then the test images, shared by both arms so that the pairing by image is kept. We report the mean difference, its 95% interval and a two-sided bootstrap *p*-value. Where an arm was fine-tuned from several zero-shot models, each draw first resamples these initialisations, then the fine-tuning seeds within each, then the images, and we also list the difference obtained from each initialisation. With three seeds per arm, resampling seeds gives few distinct combinations, so the bootstrap probably underestimates between-seed variance, and the *p*-values are not corrected for the number of comparisons. We therefore read differences of about 0.01 as consistent with an effect rather than as established, and base no conclusion on them alone.

## 5. Results

### 5.1. Zero-shot transfer

Trained only on simulated panoramics, the model segments the teeth on the 187 real DENTEX test images with a Dice of 0.755 ± 0.020 over three training seeds (Table 2). It also numbers them: mean FDI Dice is 0.582 ± 0.019, 87.1% of annotated teeth are detected, and 90.0 ± 0.1% of detected teeth receive the correct FDI number. Numbering accuracy is almost identical across seeds, while Dice and detection vary more. The model was never trained on a real image or label; the only real-label information it uses is the fixed framing crop (Section 3.4). For reference, the same network trained on all 384 labelled DENTEX images reaches a teeth Dice of 0.894 and an FDI Dice of 0.779 (Table 3), which indicates what the coarse polygons allow. These numbers are not directly comparable with the DENTEX challenge results, which evaluate bounding-box detection.

**Table 2:** Zero-shot results of the simulation-only model on the DENTEX test set (187 images). Seed 0 initialises every downstream experiment.

| Measure | Mean ± sd, 3 seeds | Seed 0 [95% CI] |
|---|---|---|
| Teeth Dice | 0.755 ± 0.020 | 0.774 [0.765, 0.783] |
| FDI Dice (mean over teeth present) | 0.582 ± 0.019 | 0.604 [0.582, 0.626] |
| Tooth detection rate | 0.871 ± 0.038 | 0.912 [0.895, 0.928] |
| Numbering accuracy | 0.900 ± 0.001 | 0.899 [0.880, 0.918] |
| Presence F1 | 0.929 ± 0.013 | 0.943 |

**Table 3:** Few-shot results on the DENTEX test set, mean ± sd over three seeds. RO = real-only (ImageNet initialisation, tuned schedule); RO-SSL = the same with the SimCLR-pretrained encoder; NoDR = fine-tuned from the no-randomization model; Slab = fine-tuned from the randomized curved-slab model; DR = fine-tuned from the randomized TDI zero-shot model (ours). The simulation arms start from their seed-0 zero-shot model; Table 4 repeats them from three. Bold: DR differs significantly from RO (paired hierarchical bootstrap over seeds and test images, *p <* 0.05; FDI Dice and numbering tested). Comparisons with RO-SSL and Slab are given in the text.

| Labelled images | Arm | Teeth Dice | FDI Dice | Numbering |
|---|---|---|---|---|
| 4 (1%) | RO | 0.793 ± 0.009 | 0.169 ± 0.042 | 0.454 ± 0.073 |
|  | RO-SSL | 0.705 ± 0.021 | 0.149 ± 0.039 | 0.497 ± 0.094 |
|  | NoDR | 0.839 ± 0.006 | 0.619 ± 0.011 | 0.886 ± 0.011 |
|  | Slab | 0.849 ± 0.008 | 0.678 ± 0.010 | 0.922 ± 0.003 |
|  | DR | 0.860 ± 0.013 | **0.702 ± 0.006** | **0.933 ± 0.006** |
| 20 (5%) | RO | 0.865 ± 0.006 | 0.620 ± 0.020 | 0.869 ± 0.016 |
|  | RO-SSL | 0.864 ± 0.005 | 0.637 ± 0.013 | 0.895 ± 0.015 |
|  | NoDR | 0.862 ± 0.007 | 0.662 ± 0.006 | 0.901 ± 0.003 |
|  | Slab | 0.869 ± 0.002 | 0.702 ± 0.006 | 0.922 ± 0.002 |
|  | DR | 0.875 ± 0.003 | **0.720 ± 0.007** | **0.935 ± 0.002** |
| 39 (10%) | RO | 0.881 ± 0.000 | 0.696 ± 0.006 | 0.923 ± 0.005 |
|  | RO-SSL | 0.880 ± 0.001 | 0.699 ± 0.004 | 0.932 ± 0.003 |
|  | NoDR | 0.872 ± 0.002 | 0.685 ± 0.007 | 0.911 ± 0.003 |
|  | Slab | 0.875 ± 0.002 | 0.718 ± 0.007 | 0.929 ± 0.004 |
|  | DR | 0.881 ± 0.004 | **0.736 ± 0.005** | **0.940 ± 0.001** |
| 96 (25%) | RO | 0.888 ± 0.001 | 0.738 ± 0.007 | 0.941 ± 0.007 |
|  | RO-SSL | 0.888 ± 0.001 | 0.742 ± 0.002 | 0.947 ± 0.001 |
|  | NoDR | 0.880 ± 0.001 | 0.708 ± 0.002 | 0.920 ± 0.003 |
|  | Slab | 0.884 ± 0.001 | 0.736 ± 0.003 | 0.933 ± 0.002 |
|  | DR | 0.886 ± 0.002 | **0.749 ± 0.002** | 0.940 ± 0.002 |
| 192 (50%) | RO | 0.890 ± 0.001 | 0.756 ± 0.005 | 0.946 ± 0.003 |
|  | RO-SSL | 0.890 ± 0.001 | 0.756 ± 0.004 | 0.950 ± 0.002 |
|  | NoDR | 0.886 ± 0.001 | 0.734 ± 0.004 | 0.933 ± 0.002 |
|  | Slab | 0.888 ± 0.001 | 0.748 ± 0.004 | 0.938 ± 0.003 |
|  | DR | 0.890 ± 0.001 | 0.762 ± 0.002 | 0.949 ± 0.001 |
| 384 (100%) | RO | 0.894 ± 0.002 | 0.779 ± 0.002 | 0.952 ± 0.002 |
|  | RO-SSL | 0.894 ± 0.000 | 0.778 ± 0.003 | 0.957 ± 0.001 |
|  | NoDR | 0.890 ± 0.001 | 0.751 ± 0.004 | 0.941 ± 0.002 |
|  | Slab | 0.892 ± 0.000 | 0.762 ± 0.001 | 0.943 ± 0.002 |
|  | DR | 0.894 ± 0.000 | 0.774 ± 0.002 | 0.950 ± 0.002 |

Visual inspection explains much of the remaining Dice gap (Fig. 2). The predictions follow tooth contours and leave interproximal gaps empty, whereas the DENTEX polygons are straight-edged and include those gaps. Dice therefore partly measures agreement with an annotation style, which is why we also report the tooth-level measures. On the 105 held-out synthetic test volumes the model reaches a teeth Dice of 0.882, IAC 0.745 / 0.763 (left / right), sinus 0.709, pulp 0.668 and incisive canal 0.460. On real images the predicted canals are anatomically plausible: they run below the molar roots and rise into the ramus. Real canal accuracy is measured on CONTACT in Section 5.7.

**Figure 2:**
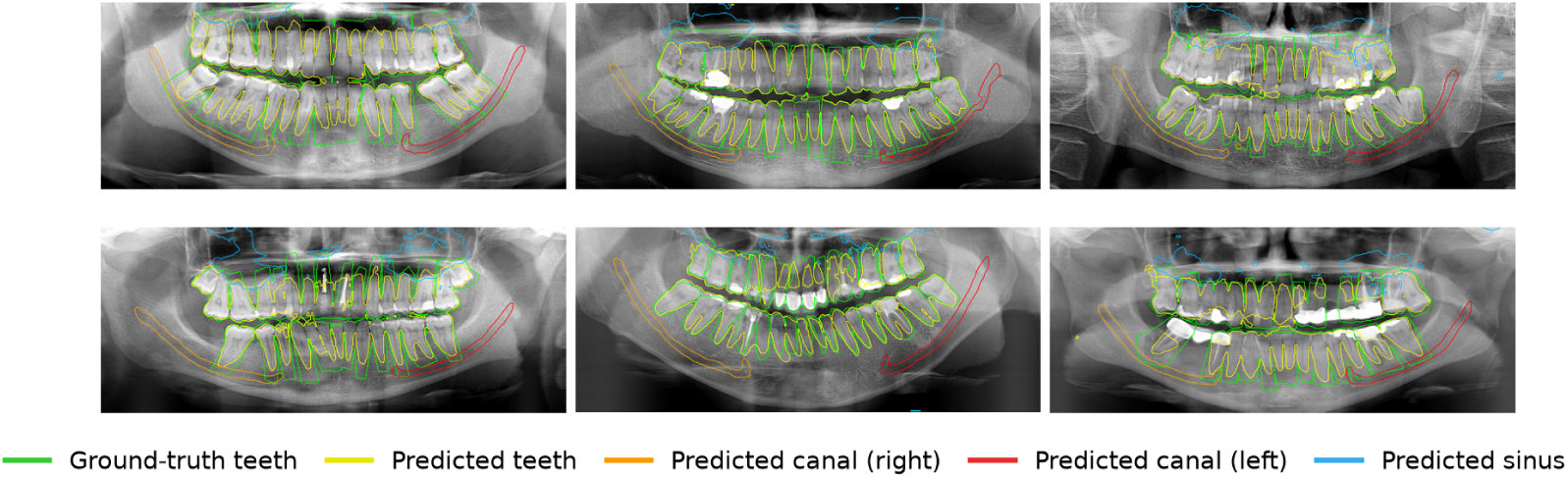
Zero-shot predictions of the simulation-only model on real DENTEX test panoramics [4]. The model was trained without any real image; real labels were used only to set the fixed framing crop (Section 3.4). Predicted tooth outlines follow the tooth contours, while the ground-truth polygons are straight-edged and include interproximal gaps. Canals and sinus are predicted but have no ground truth in DENTEX.

All downstream experiments (few-shot, crops, contact) start from training seed 0. It was the first model we trained and was fixed as the initialisation before seeds 1 and 2 existed; those were trained later to measure the seed variance, and seed 0 turned out to be the best of the three on DENTEX. Seed 0 was therefore not selected on the test set, but the downstream experiments start from a better-than-average model. We report its numbers with bootstrap confidence intervals alongside the mean, so that the starting point of those experiments is clear, and we repeated the DENTEX few-shot experiments from seeds 1 and 2 (Table 4); the conclusions do not change.

**Table 4:**
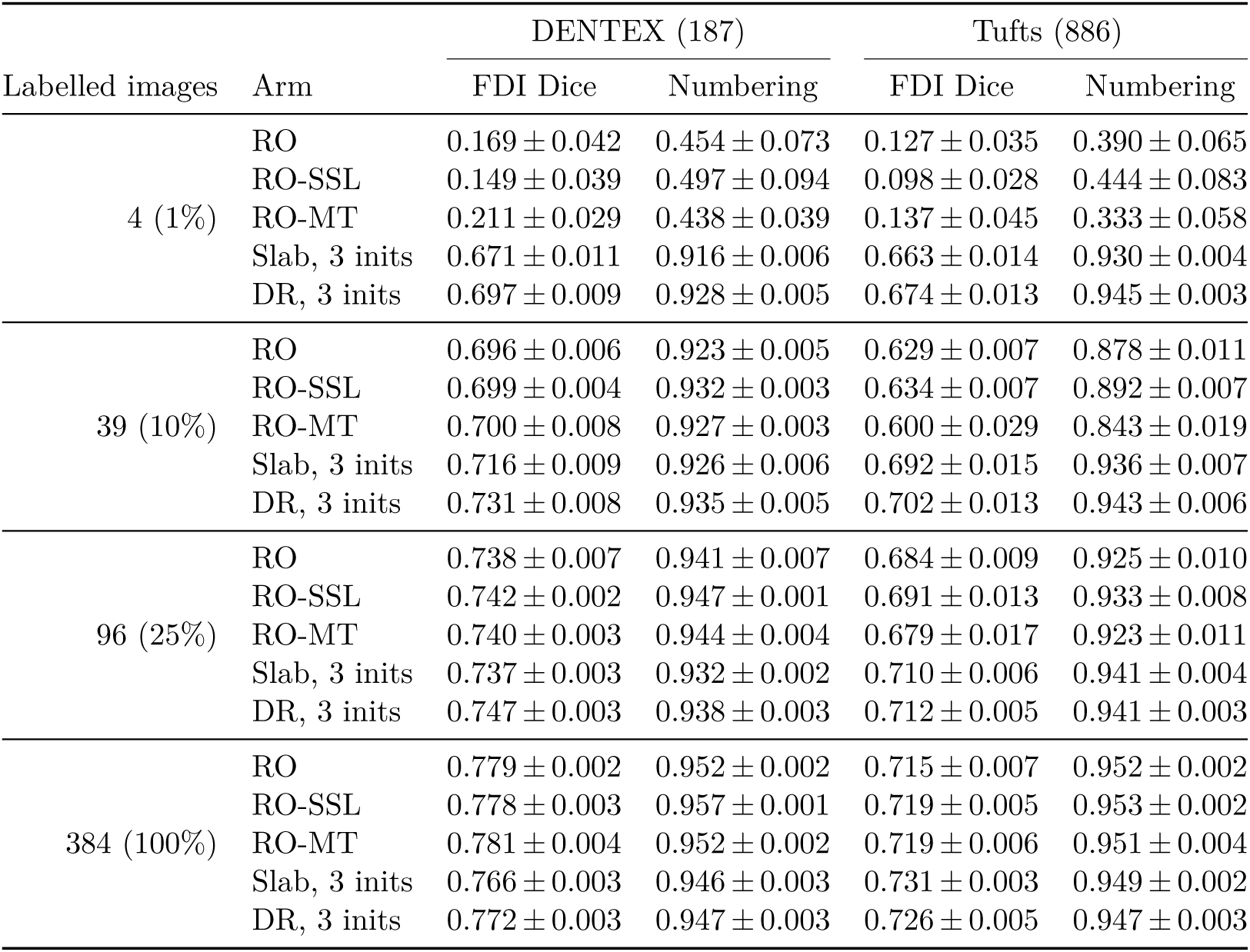
Few-shot results with three zero-shot initialisations (seeds 0–2) × three fine-tuning seeds for the simulation arms (9 runs; mean ± sd), and three seeds for the real-only arms. RO-MT = real-only with a mean teacher on the unlabelled DENTEX images; other abbreviations as in Table 3. Models are trained on DENTEX labels; Tufts is tested without further training. Paired comparisons are given in the text.

### 5.2. Few-shot: simulation replaces most labels when labels are scarce

Simulation pretraining helps most when real labels are scarce (Table 4, Fig. 3). We quote the design with three zero-shot initialisations × three fine-tuning seeds, which separates the effect of simulation from that of a particular starting model. With four labelled images, sim→real reaches an FDI Dice of 0.697 ± 0.009 and a numbering accuracy of 0.928 ± 0.005. The tuned real-only model reaches 0.169 ± 0.042 and 0.454 ± 0.073 on the same images. Real-only training needs about ten times more labels to catch up: with 39 images it reaches an FDI Dice of 0.696 and a numbering accuracy of 0.923, what sim→real achieves with four. Sim→real is ahead of real-only training by 0.528 FDI Dice with four images and by 0.035 [+0.022, +0.046] with 39 (*p <* 0.001), from every initialisation, and on numbering up to 39 images (*p* ≤ 0.044). At 96 images the lead shrinks to 0.009 [+0.000, +0.019] (*p* = 0.046), which we read as at most a small effect. With all 384 images real-only training is ahead on FDI Dice (0.779 vs. 0.772, *p* = 0.015) and level on numbering. The full sweep over six budgets, fine-tuned from the seed-0 model, shows the same picture (Table 3); with 20 images sim→real is still clearly ahead (FDI 0.720 vs. 0.620, numbering 0.935 vs. 0.869). Simulation therefore replaces most real labels in the low-data regime but adds little once a moderately sized labelled set exists. Teeth-union Dice behaves similarly but with smaller gaps: the outline of the dentition in DENTEX’s annotation style is learned from few images, while the identity of each tooth is not.

**Figure 3:**
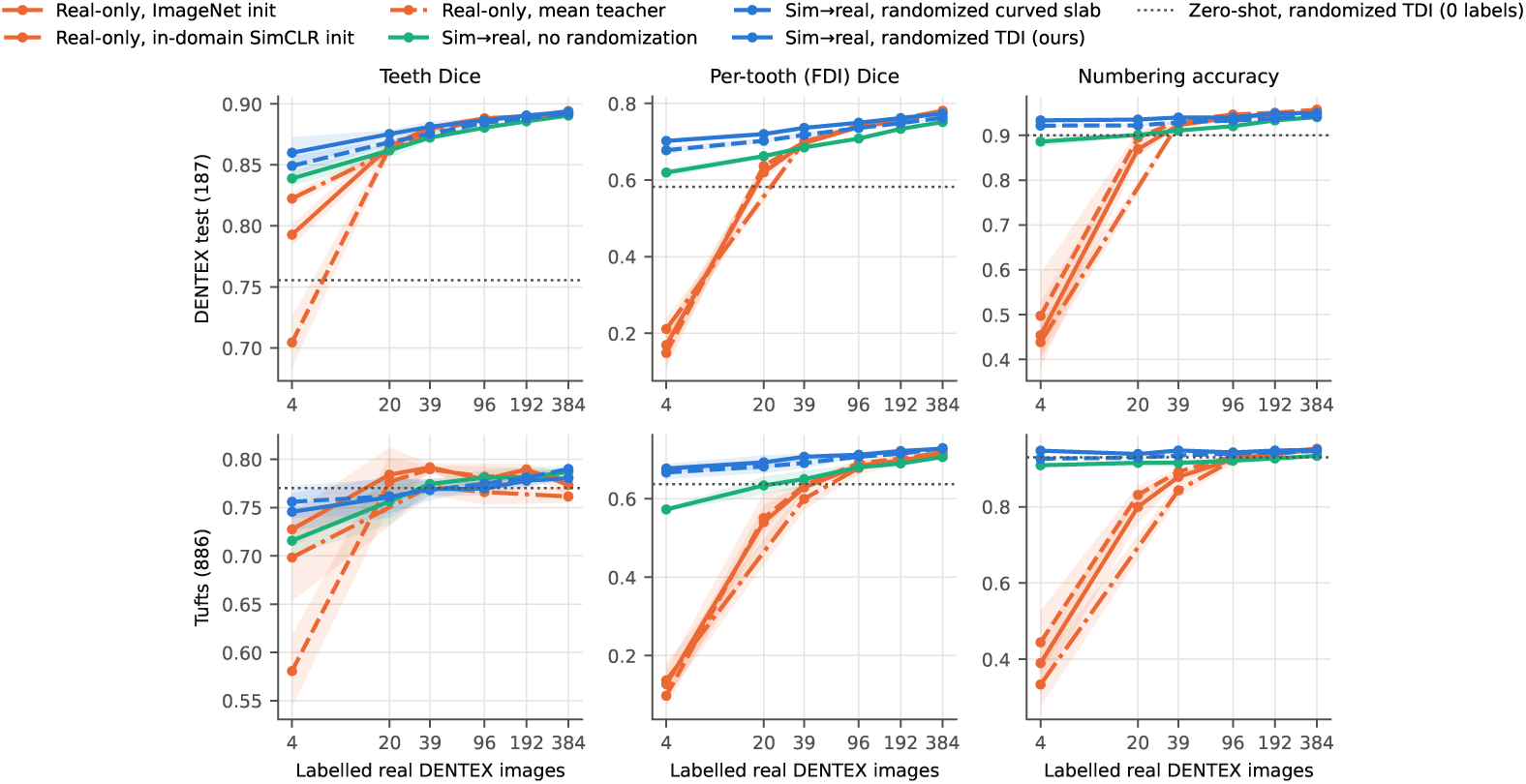
Few-shot results as a function of the number of labelled real DENTEX images (mean over three seeds; bands show ± one sd), tested on the DENTEX test set (top) and, without any further training, on the 886 Tufts images (bottom). Hue marks the family (orange: real-only; blue: randomized simulation; green: unrandomized simulation) and line style the variant within it. The dotted line is the zero-shot randomized TDI model.

Randomization matters here too. Fine-tuning from the no-randomization model also helps at small budgets (FDI 0.619 with four images), so even unrandomized simulation carries useful anatomical information. But it is below the randomized model at every budget, and from 39 images it falls behind real-only training (FDI 0.751 vs. 0.779 with all 384 images). Pretraining on unrandomized renders seems to leave the network committed to the simulator’s appearance, which then has to be unlearned.

In-domain self-supervised pretraining does not close the gap. Initialising the real-only model with the SimCLR encoder trained on the 2,098 unlabelled DENTEX images changes FDI Dice by at most 0.02 at any budget, none of it significant, and raises numbering accuracy slightly at 20, 39 and 384 images (+0.005 to +0.026, *p* ≤ 0.041). With four labelled images it is no better than ImageNet initialisation (FDI 0.149, numbering 0.497). Sim→real is ahead of it on FDI Dice up to 96 images (*p* ≤ 0.027) and on numbering up to 20 images (*p <* 0.001). With all 384 images the SSL arm is marginally ahead on numbering (0.957 vs. 0.950, *p* = 0.038).

Using the unlabelled images during training, with a mean teacher, does not close the gap either. Its FDI Dice is within 0.005 of real-only training from 39 images on (*p* ≥ 0.39), and with four labelled images it reaches 0.211 ± 0.029 against 0.169 for real-only (*p* = 0.09) and 0.697 for sim→real (Table 4). Sim→real is ahead of it by 0.030 FDI Dice at 39 images (*p <* 0.001); with all 384 images the mean teacher is ahead by 0.009 (*p* = 0.007). Unlabelled real images, whether used for contrastive pretraining or for consistency training, thus teach the network little that helps tooth identity, whereas the simulated labels do.

### 5.3. Which randomization factors matter

The paired ablation (Table 5, Fig. 4) separates the factors into three groups. The reference reaches a teeth Dice of 0.734 ± 0.004 and a numbering accuracy of 0.911 ± 0.004 with the shorter ablation schedule. The ablation and the retuning below are measured on the test set. To make sure that no decision depends on it, we repeated every comparison on the 62 real validation images, using the validation Dice logged at each run’s selected checkpoint. The sign of every factor’s mean effect on teeth Dice agrees with the test set, and the ranking differs only by a swap of two small effects, spine and arch jitter (Table 5, last column). The conclusions and the retuning would therefore be the same if made on validation alone.

**Figure 4:**
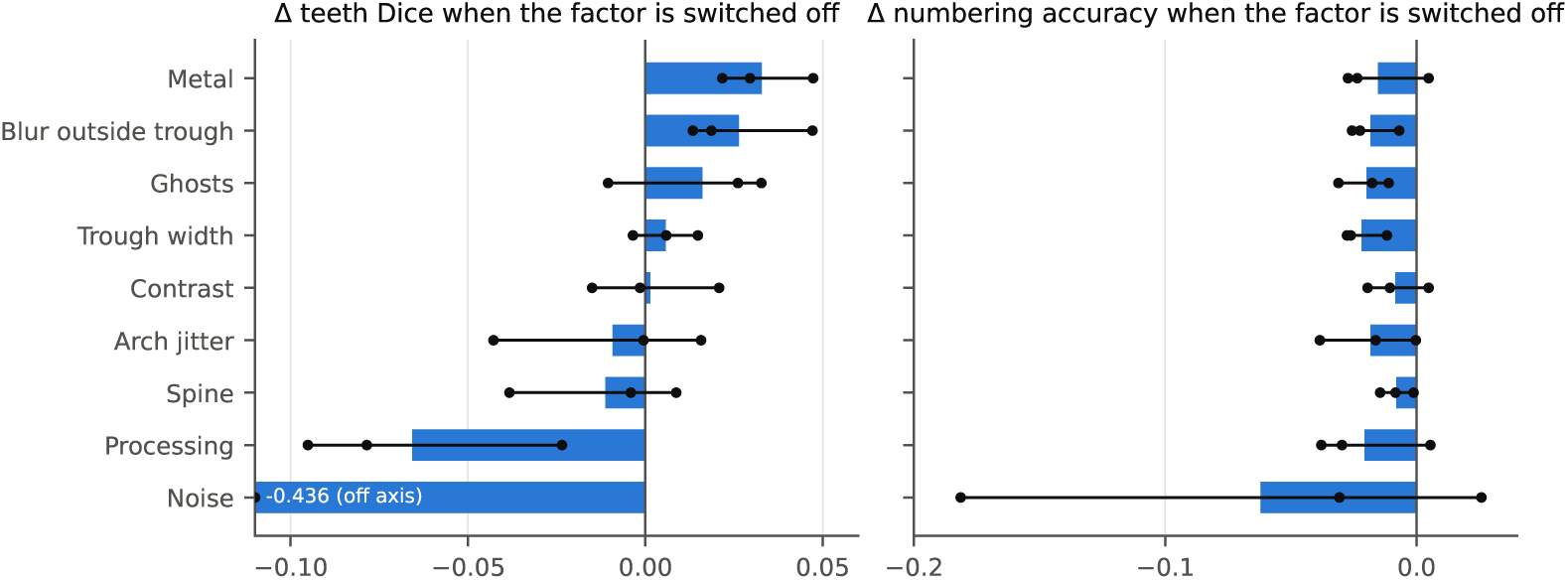
Paired ablation: change in DENTEX teeth Dice (left) and numbering accuracy (right) when one factor is switched off. Bars show the mean, dots the three seeds; the noise bar extends beyond the axis.

**Table 5:** Paired per-factor ablation on the DENTEX test set. Each Δ is relative to the reference trained with the same seed; brackets give the minimum and maximum over three seeds. The last column repeats the teeth-Dice comparison on the 62 real validation images (mean over seeds).

| Factor removed | Δ teeth Dice | Δ numbering | Same sign in 3/3 seeds | Δ teeth Dice, val. |
|---|---|---|---|---|
| Noise | −0.436 [−0.547, −0.344] | −0.062 [−0.181, +0.026] | teeth | −0.430 |
| Processing | −0.066 [−0.095, −0.023] | −0.021 [−0.038, +0.006] | teeth | −0.086 |
| Spine | −0.011 [−0.038, +0.009] | −0.008 [−0.015, −0.001] | numbering | −0.010 |
| Arch jitter | −0.009 [−0.043, +0.016] | −0.018 [−0.039, −0.000] | numbering | −0.015 |
| Contrast | +0.001 [−0.015, +0.021] | −0.008 [−0.019, +0.005] | – | +0.006 |
| Trough width | +0.006 [−0.004, +0.015] | −0.022 [−0.028, −0.012] | numbering | +0.010 |
| Ghosts | +0.016 [−0.010, +0.033] | −0.020 [−0.031, −0.011] | numbering | +0.021 |
| Blur outside trough | +0.026 [+0.013, +0.047] | −0.018 [−0.026, −0.007] | teeth, numbering | +0.034 |
| Metal | +0.033 [+0.022, +0.047] | −0.015 [−0.027, +0.005] | teeth | +0.041 |

*Image-level noise is essential.* Without it, teeth Dice drops by 0.436 [−0.547, −0.344], while accuracy on the synthetic test set stays the same or improves: without noise the model fits the simulator but does not transfer. *Vendor-style processing* comes second (−0.066 [−0.095, −0.023]). Both effects appear in every seed.

*The panoramic geometry factors* (trough width, ghosts, blur outside the trough, arch jitter, spine) change teeth Dice by at most ±0.03. Removing any of them lowers numbering accuracy, by 0.008 to 0.022, and the drop appears in all three seeds for each of them. These factors help the model tell neighbouring teeth apart rather than outline them.

*Metal randomization, as configured, hurts.* Removing it raises teeth Dice by 0.033 [0.022, 0.047] in every seed, at a small cost in numbering (−0.015). **Retuning the ranges.** The ablation suggested two changes, which we tested under the same protocol (Table S1). Narrowing the metal range from ×1–3 to ×0.8–1.5 recovers most of the metal-off gain (teeth +0.024) with a smaller numbering cost. Widening the image-level ranges (photon count, read noise, detector blur, background subtraction, unsharp masking, gamma) improves teeth Dice by 0.031 and FDI Dice by 0.033 in every seed, with numbering unchanged. It is the only change that improves outline and per-tooth Dice at no cost to enumeration. On the validation images the three changes give +0.033, +0.041 and +0.053 teeth Dice, in the same order.

We then retrained the full model with the narrower metal range and the wider image ranges, three seeds each, and compared it with three seeds of the original recipe (Table S2). On real panoramics the retuned model is better and more stable: teeth Dice 0.773 ± 0.008 vs. 0.755 ± 0.020, and detection 0.914 vs. 0.871, with unchanged numbering. But it is worse on the structures that lack real labels. On synthetic test volumes the IAC falls from 0.746 / 0.755 to 0.721 / 0.721 and implants from 0.687 to 0.573. The canal loss carries over to real images: a crop model trained with the retuned recipe reaches a CONTACT canal Dice of 0.397 ± 0.084, against 0.479 ± 0.039 for the original, and it is lower in every seed pair (Table S3). Stronger image-level randomization thus trades the thin, low-contrast canal against the teeth. We keep the original recipe as our main model. The ablation’s conclusions are drawn on teeth and should not be generalised to every structure. Because the retuned recipe was not adopted, no headline result depends on the test-set tuning.

### 5.4. Randomization versus no randomization and image translation

Without randomization, simulation does not transfer at all (Table 6; all differences to the randomized model *p <* 0.001). Trained on nominal renders only, the model reaches a teeth Dice of 0.277 ± 0.070 on DENTEX, detects 8% of the teeth and numbers 19% of those correctly, even though it fits the synthetic data well. This mirrors the ablation, where removing image-level noise alone cost 0.44 Dice.

**Table 6:**
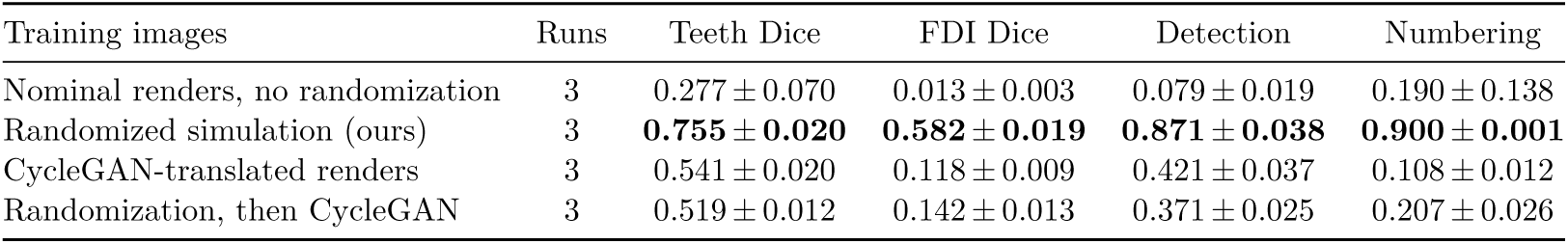
Zero-shot results by source of training images (DENTEX test).

| Training images | Runs | Teeth Dice | FDI Dice | Detection | Numbering |
|---|---|---|---|---|---|
| Nominal renders, no randomization | 3 | 0.277 ± 0.070 | 0.013 ± 0.003 | 0.079 ± 0.019 | 0.190 ± 0.138 |
| Randomized simulation (ours) | 3 | **0.755 ± 0.020** | **0.582 ± 0.019** | **0.871 ± 0.038** | **0.900 ± 0.001** |
| CycleGAN-translated renders | 3 | 0.541 ± 0.020 | 0.118 ± 0.009 | 0.421 ± 0.037 | 0.108 ± 0.012 |
| Randomization, then CycleGAN | 3 | 0.519 ± 0.012 | 0.142 ± 0.013 | 0.371 ± 0.025 | 0.207 ± 0.026 |

The CycleGAN-translated renders look convincingly real (Fig. 5), yet segmentation trained on them also transfers far worse than randomized simulation. Over three CycleGAN seeds, teeth Dice is 0.541 *±* 0.020 vs. 0.755 *±* 0.020, FDI Dice 0.118 *±* 0.009 vs. 0.582 *±* 0.019, and numbering accuracy 0.108 *±* 0.012 vs. 0.900 *±* 0.001. Every translator fails in the same way, so this is not an unlucky run. Adding our image-level randomization before translation helps numbering a little but not outlines (teeth Dice 0.519 ± 0.012, numbering 0.207 ± 0.026). The samples show why: the unpaired translation changes the anatomy. Bright restorations disappear, and tooth outlines and gaps shift, so the projected labels no longer describe the image. Per-tooth identity suffers most, because it depends on exactly the details the translation alters. A simulator whose labels stay correct under every randomization avoids this failure. One caveat: we used the standard architecture, without structure-preserving losses.

**Figure 5:**
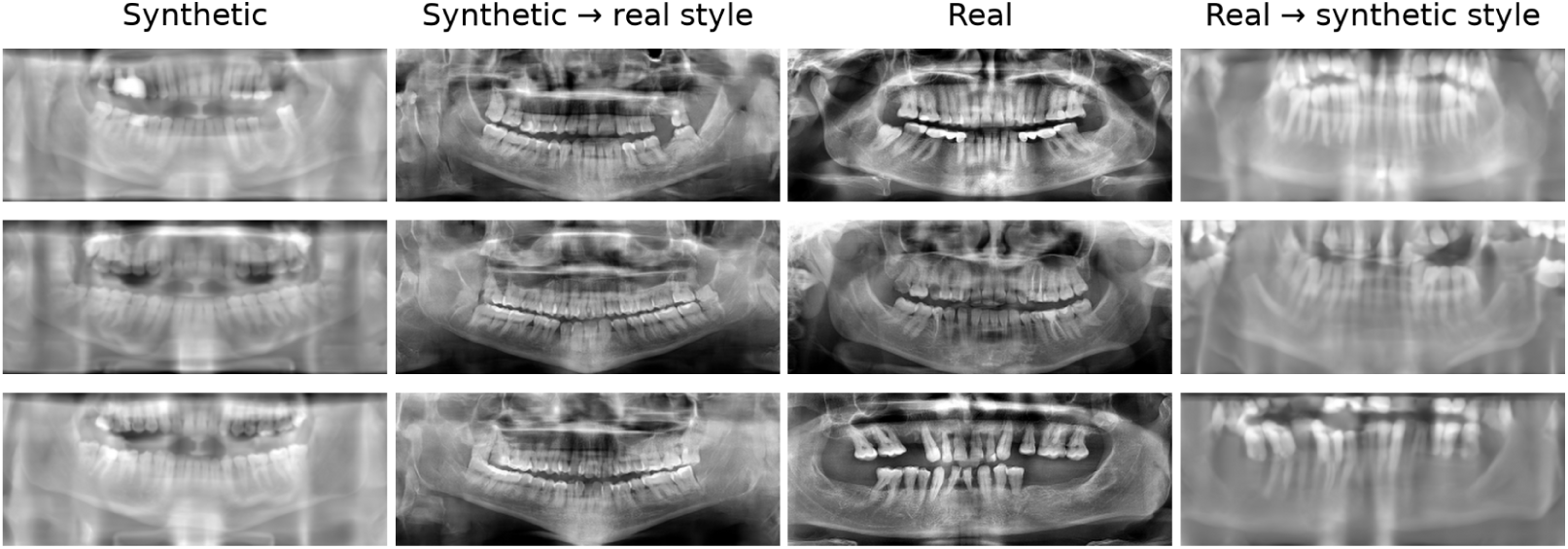
CycleGAN translation between nominal synthetic renders and real DENTEX panoramics [4]. The translated images look realistic, but the translation alters anatomy: restorations vanish or appear and tooth outlines shift, so the projected labels no longer match the translated image.

Translating in the other direction, as NeBLa does, avoids corrupting the training labels but fails as well (Table 7). Real images mapped into the simulator’s style and segmented by the randomized zero-shot models give a teeth Dice of 0.434 ± 0.064 and an FDI Dice of 0.042 ± 0.025 on DENTEX (3 models × 3 translators), against 0.755 and 0.582 when the same models see the real images directly. For the models trained without randomization, translation raises teeth Dice from 0.277 to 0.411 ± 0.068 but leaves per-tooth Dice near zero (0.035). The reverse generator has the same weakness as the forward one: it alters the tooth outlines and restorations that segmentation relies on. The results also depend on which translator is used (DENTEX teeth Dice 0.34 to 0.53).

**Table 7:**
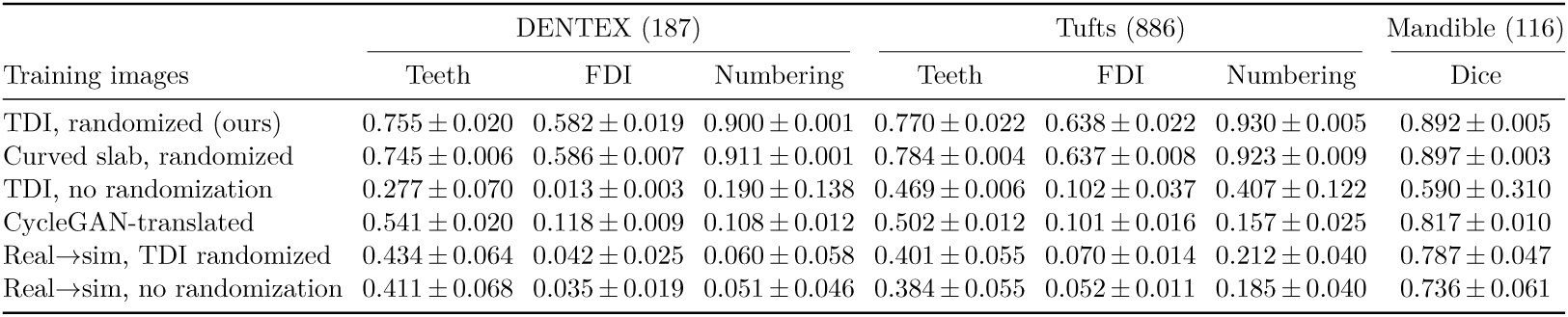
Zero-shot results by source of training images on DENTEX and on the two external test sets, mean ± sd over three seeds. Real→sim: real test images translated into the simulator’s style by each of three CycleGANs and segmented by the three zero-shot models (9 runs). No model was trained, tuned or selected on Tufts or the mandible set. Mandible references: all-foreground prediction 0.714, supervised in-domain model (5-fold cross-validation, ImageNet initialisation) 0.906, inter-rater agreement 0.987.

### 5.5. Rotational geometry versus a curved slab

Replacing the rotational TDI model by a curved summed slab, with the same randomization of everything else, does not change zero-shot transfer (Table 7). On DENTEX the two simulators reach the same teeth and FDI Dice (*p* ≥ 0.30), and the slab model numbers teeth slightly better (0.911 vs. 0.900, *p* = 0.035). On Tufts and on the mandible no difference is significant (*p* ≥ 0.14). The slab models are also more consistent across seeds. What carries zero-shot transfer is therefore the randomization and the exact projected labels, not the rotational geometry.

After fine-tuning on DENTEX labels, the TDI-initialised model is ahead of the slab-initialised one. A single starting model per simulator would confound this with the luck of the seed: seed 0 is the best of the three TDI models (DENTEX FDI Dice 0.604 against 0.571 and 0.572) but the worst of the three slab models (0.579 against 0.586 and 0.592). We therefore fine-tuned both simulators from all three zero-shot models (Table 4). With this design the TDI arm is ahead on DENTEX FDI Dice by 0.026 [+0.012, +0.040] with four images, 0.015 [+0.004, +0.026] with 39 and 0.010 [+0.004, +0.017] with 96 (*p* ≤ 0.008), and each of the three TDI initialisations is ahead of the slab arm at these budgets (+0.009 to +0.031). With all 384 images the difference is 0.005 (*p* = 0.10). On Tufts the TDI arm numbers teeth better with four images (+0.015, *p <* 0.001), but no FDI difference is significant (*p* ≥ 0.12). So the rotational geometry does not help zero-shot, yet it gives a slightly better starting point for fine-tuning on the source whose labels are used. The difference is small, three initialisations are few, and the slab also removes the spine and far-side structures, so this tests the projection model as a whole rather than any single effect.

### 5.6. External tests: Tufts and the mandible

#### Tufts

The zero-shot model transfers to a second source as well as to DENTEX (Table 7): teeth Dice 0.770 ± 0.022, FDI Dice 0.638 ± 0.022, detection 0.855 ± 0.028 and numbering accuracy 0.930 ± 0.005 over three seeds (seed 0, the initialisation of all fine-tuning: FDI Dice 0.663 [0.647, 0.678], numbering 0.934 [0.926, 0.941]). The baselines fail here too: without randomization FDI Dice is 0.102, after CycleGAN translation 0.101. Tufts tooth masks follow the tooth contours, unlike DENTEX polygons. Accordingly, models fine-tuned on DENTEX labels do not segment the Tufts outline better than the zero-shot model (teeth Dice 0.76–0.79 for every arm from 20 images on; Fig. 3), which supports our reading that much of the DENTEX teeth-Dice gap reflects annotation style.

Tested on Tufts, the DENTEX-trained few-shot models rank as on DENTEX, but the advantage of simulation lasts longer. Over three initialisations, sim→real is ahead of real-only training by 0.547 FDI Dice with four images, 0.073 with 39, 0.027 [+0.017, +0.039] with 96 and 0.011 [+0.002, +0.020] with all 384 (*p* ≤ 0.022; Table 4), from every initialisation. On DENTEX, the source of the labels, real-only training had caught up by 96 images. A model pretrained on simulation thus generalises better to a new source than one trained on the same real labels alone, although the difference at large budgets is about 0.01 and its numbering is level. The mean teacher is not better than real-only on Tufts at any budget, and with 39 images it is worse (FDI Dice 0.600 vs. 0.629), which suggests that its standard settings (consistency weight 0.1, decay 0.99), which we did not tune, are not ideal for this task.

#### Mandible

The mandible has no real label anywhere in our training. On the 116 panoramics of Abdi and Kasaei [31], the zero-shot model segments it with a Dice of 0.892 ± 0.005 over three seeds (seed 0: 0.897 [0.876, 0.916]) against the mean of the two dentists. This lies between the trivial all-foreground prediction (0.714) and the agreement of the two dentists (0.987). Without randomization the result depends on the seed (0.590 ± 0.310); the CycleGAN models reach 0.817 ± 0.010.

A model trained on the mandible set’s own labels shows how good 0.892 is. With cross-validation on all ∼93 training images per fold, the supervised model reaches 0.906 ± 0.003 from ImageNet, only 0.014 [+0.001, +0.026] above the zero-shot model, which never saw a mandible label. With five labelled images it reaches 0.873 ± 0.020, below zero-shot, though not significantly. Starting from the zero-shot model helps in both regimes: 0.918 ± 0.003 with all images (+0.012 over ImageNet, *p* = 0.006) and 0.889 ± 0.014 with five, level with zero-shot. Five in-domain labels therefore do not improve on what simulation provides without any. Simulation alone gets within about 0.01 Dice of in-domain supervision, and still adds to it when the labels are available.

### 5.7. Third molar, canal and contact on real crops (preliminary)

These experiments start from a single crop model, the weakest of three, and the contact signal is weak; we report them as a preliminary test of whether 3D relations computed from CBCT can be learned from the panoramic image.

#### Segmentation

The zero-shot crop model segments the third molar on the 444 CONTACT test crops with a Dice of 0.611 and the canal with 0.436 (seed 0, which initialises the contact experiments). Crop models vary considerably with the training seed. Over three seeds, molar Dice is 0.672 ± 0.058 and canal Dice 0.479 ± 0.039, and seed 0 is the weakest (Table S3). Molar outlines are often tight, with per-image Dice of 0.85–0.95 (Fig. 6). Failures mostly come from segmenting the neighbouring second molar. CONTACT’s canal masks are drawn as wide bands between the cortical lines, while our projected label is the canal lumen, which caps canal Dice.

**Figure 6:**
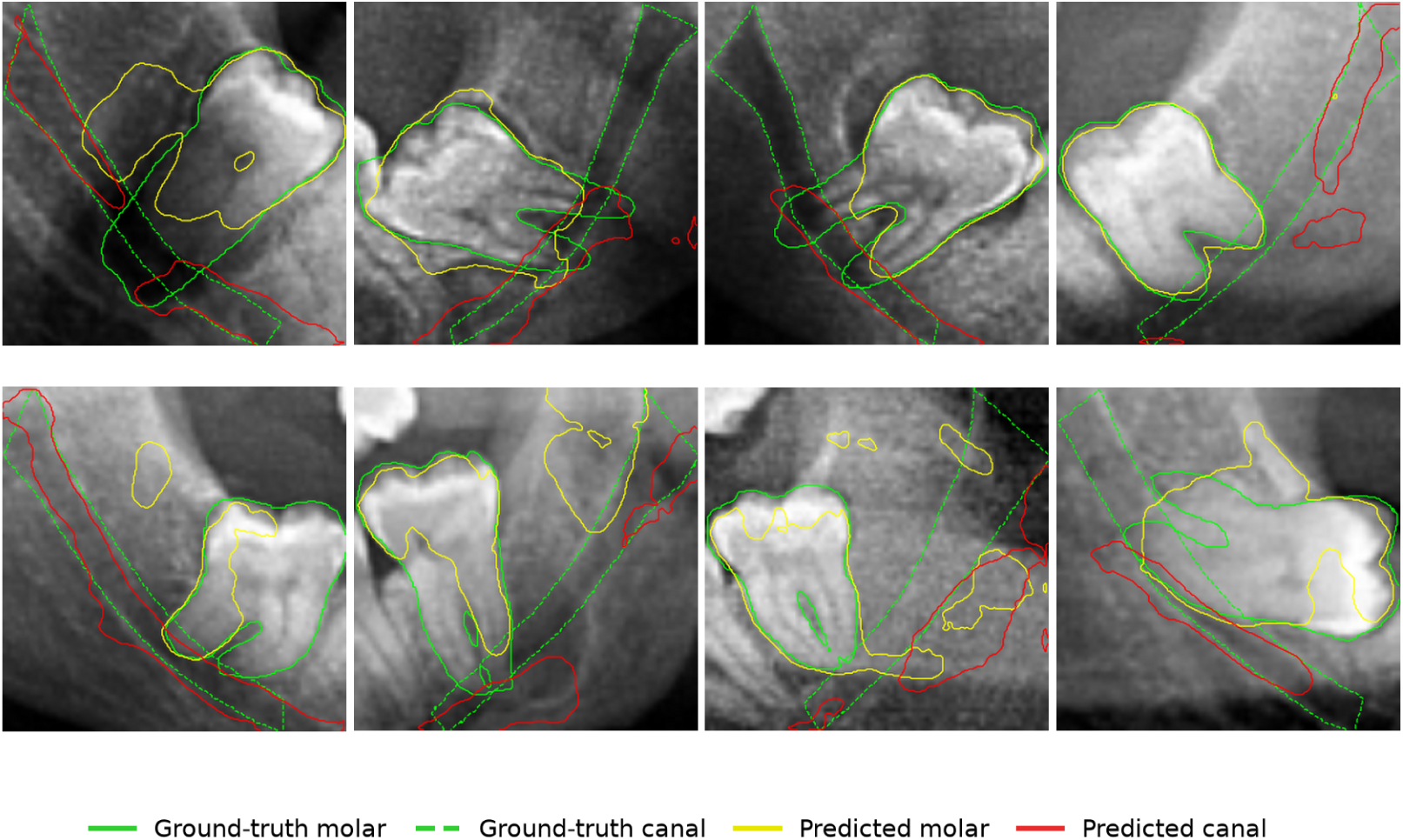
Zero-shot crop-model predictions on CONTACT test crops [11] (group 1, matched resolution). CONTACT’s canal masks are wide bands between the cortical lines; our projected canal label is the narrower lumen.

#### Predicted overlap carries no signal; true overlap does

The predicted molar–canal overlap fraction of the zero-shot crop model gives a contact AUC of 0.510, and 0.468 for contact vs. overlap without contact (group 1 vs. 3), both at chance. This reflects our weak zero-shot canal segmentation (Dice 0.436), not a lack of information in the radiograph: the overlap of the ground-truth masks separates contact with an AUC of 0.717 on the test set (0.60 for group 1 vs. 3), and the best single expert-scored radiographic sign supplied with CONTACT reaches 0.72 (Table 8).

**Table 8:**
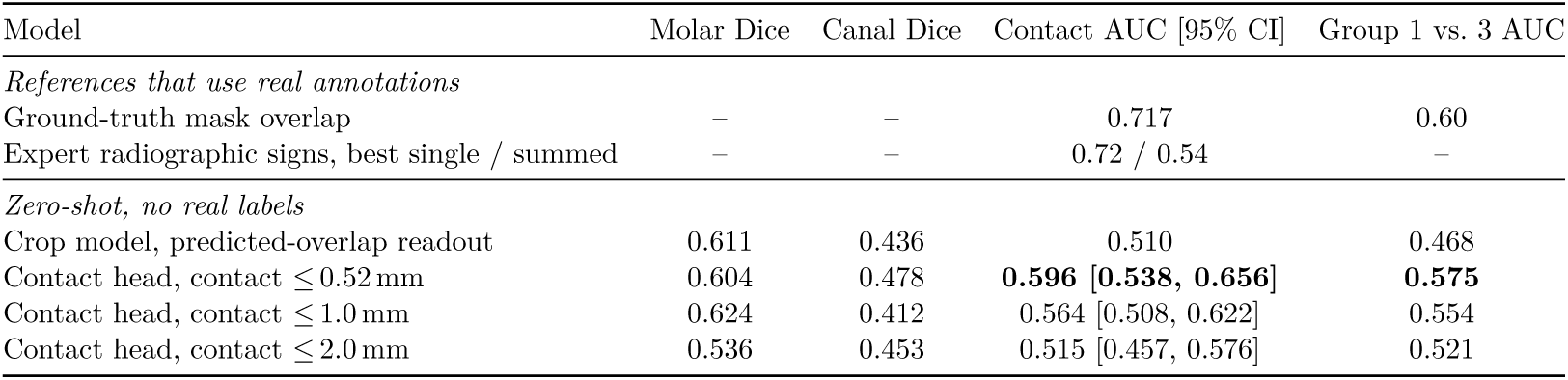
Contact prediction on the CONTACT test set (444 crops, matched resolution). The first two rows use real masks or expert scores and are references, not competitors; the zero-shot models use no real label.

#### The contact head learns a weak signal without real contact labels

Trained only on synthetic crops with labels from 3D geometry, the head reaches an AUC of 0.596 [0.538, 0.656] on the real test set, and 0.575 for group 1 vs. 3 (Table 8). This is below the ground-truth overlap and the best expert sign (interruption of the canal’s white line), both of which rely on real annotations; the six expert signs summed give 0.54. The head’s value is that it needs no real contact label at all, and that it adds signal beyond the same model’s own predicted-overlap readout (0.540). Looser contact definitions transfer worse (≤ 1 mm: 0.564; ≤ 2 mm: 0.515), and the validation set agrees, so we keep the a-priori definition. The matched-resolution protocol was fixed before evaluation, from the scale analysis in Section 3.5; at native resolution the AUC is 0.605 [0.546, 0.665].

Validation AUC on CONTACT (0.77–0.78) is well above test AUC. We examined the cause after observing the gap: the official test set appears intrinsically harder, since even the ground-truth mask overlap separates contact with an AUC of 0.717 on test against 0.763 on validation and 0.770 on training, and the test crops are blurrier. Contact is also far more prevalent in CONTACT (74%) than in our synthetic population (33%). AUC does not depend on prevalence, but any operating threshold would have to be recalibrated on real data.

#### Few-shot contact

CBCT pretraining helps when real labels are very scarce, and real-only training is as good or better once they are available (Table 9, Fig. 7). With nine labelled crops, sim→real reaches a contact AUC of 0.579 ± 0.017 against 0.445 ± 0.043 (difference +0.134 [+0.048, +0.219], *p* = 0.003), and a canal Dice of 0.674 vs. 0.495 (*p <* 0.001). The real-only model at this budget is below chance, so it has learned a spurious cue. From 44 crops on, no difference in contact AUC is significant: sim→real is ahead by 0.027–0.040 at 44 and 88 crops (*p* ≥ 0.40), and real-only by 0.032–0.047 at 439 and 878 crops (*p* ≥ 0.11), reaching 0.745 ± 0.030 with all 878 crops against 0.698 ± 0.012. Real-only training segments the canal significantly better from 88 crops on (*p* ≤ 0.008). The synthetic prior therefore does not carry over to CONTACT’s harder test split once real labels are available. A plausible cause for the canal gap is the label definition: our labels mark the canal lumen, CONTACT’s masks a wider band. A fine-tuned model has to unlearn the narrower definition, and the higher learning rate, which lets it move further from its initialisation, narrows the gap (with all crops, canal Dice 0.846 at learning rate 10*^−^*^3^ vs. 0.829 at 3 *·* 10*^−^*^4^).

**Figure 7:**
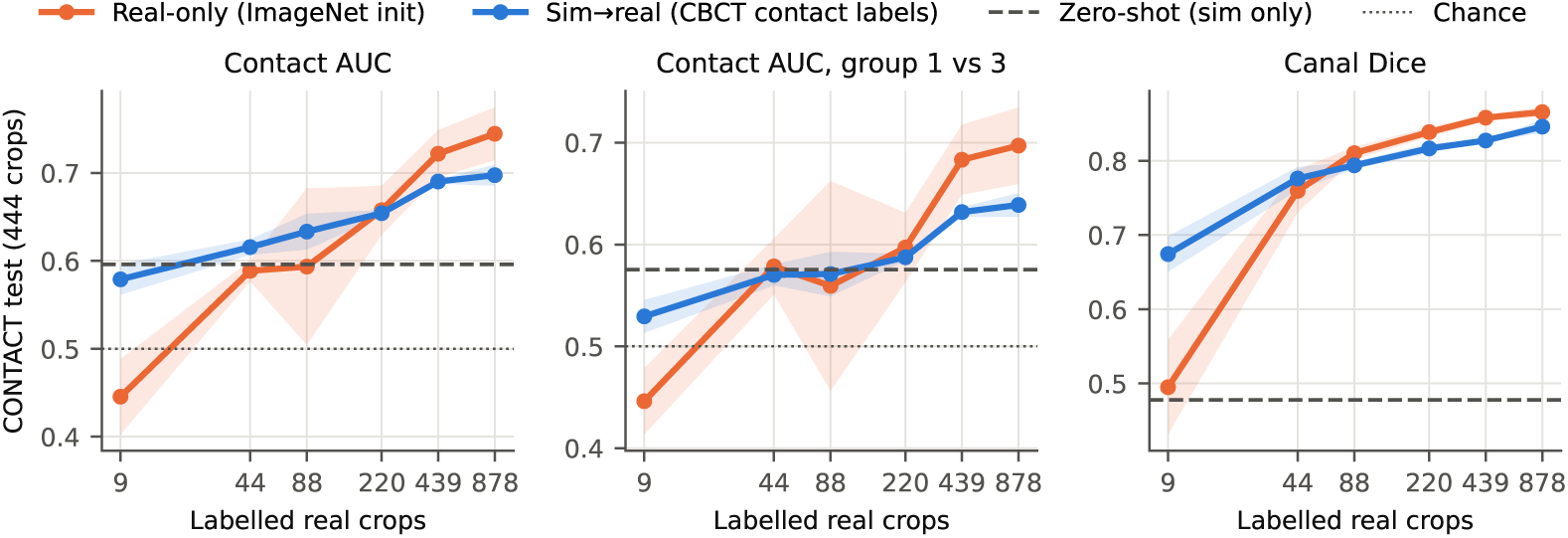
Few-shot contact on the CONTACT test set as a function of the number of labelled real crops (mean over three seeds; bands show ± one sd). Both arms use the same schedule. The dashed line is the zero-shot contact model; the dotted line is chance.

**Table 9:** Few-shot contact on the CONTACT test set, mean ± sd over three seeds. Both arms are trained with learning rate 10*^−^*^3^ for 90 epochs. RO = real-only (ImageNet initialisation); S2R = fine-tuned contact model. Bold: the better arm where the difference is significant (paired hierarchical bootstrap over seeds and test crops, *p <* 0.05).

| Labelled crops | Arm | Contact AUC | Group 1 vs. 3 AUC | Canal Dice |
|---|---|---|---|---|
| 9 (1%) | RO | 0.445 ± 0.043 | 0.446 ± 0.033 | 0.495 ± 0.064 |
|  | S2R | **0.579 ± 0.017** | 0.529 ± 0.016 | **0.674 ± 0.024** |
| 44 (5%) | RO | 0.589 ± 0.012 | 0.579 ± 0.027 | 0.760 ± 0.029 |
|  | S2R | 0.616 ± 0.009 | 0.570 ± 0.010 | 0.776 ± 0.016 |
| 88 (10%) | RO | 0.594 ± 0.089 | 0.559 ± 0.103 | **0.811 ± 0.008** |
|  | S2R | 0.633 ± 0.020 | 0.571 ± 0.022 | 0.794 ± 0.005 |
| 220 (25%) | RO | 0.658 ± 0.028 | 0.597 ± 0.034 | **0.839 ± 0.007** |
|  | S2R | 0.654 ± 0.004 | 0.587 ± 0.003 | 0.817 ± 0.006 |
| 439 (50%) | RO | 0.722 ± 0.027 | 0.683 ± 0.034 | **0.858 ± 0.004** |
|  | S2R | 0.690 ± 0.002 | 0.632 ± 0.005 | 0.828 ± 0.002 |
| 878 (100%) | RO | 0.745 ± 0.030 | 0.697 ± 0.038 | **0.866 ± 0.006** |
|  | S2R | 0.698 ± 0.012 | 0.639 ± 0.012 | 0.846 ± 0.009 |

## 6. Discussion

### What simulation buys

The clearest result is tooth enumeration. A model that has only seen simulated panoramics numbers 90% of detected real teeth correctly. Four real images raise this to 93%, a level that real-only training reaches only with about 40 or more labelled images. Two features of the simulated data probably explain this. First, every render has a complete, exact FDI label for every tooth in the volume, including teeth that are hard to see because they overlap or are blurred. Second, the projection preserves the 3D order of the arch. Real-only training with few labels learns the outline of the dentition but not which tooth is which, and that is the information simulation supplies. Unlabelled real images did not supply it: neither SimCLR initialisation nor mean-teacher consistency training changed per-tooth Dice appreciably. We tested one method of each kind, with standard settings, so this does not show that unlabelled images cannot help. The benefit of simulation is limited to the low-data regime: once about 100 labelled images are available, a well-tuned real-only model does as well on the source of the labels, and the remaining advantage on a second source is about 0.01. For teeth, which already have public labels, simulation is therefore mainly a way to need far fewer of them. Its larger promise is for structures without any public labels, which our evaluation can only partly test.

### What makes a panoramic simulator work

The ablation suggests a division of labour. The image-level factors (noise, detector blur and vendor processing) decide whether anything transfers at all. Without noise, real teeth Dice collapses to about 0.30 even though synthetic accuracy is unchanged. The geometry factors, which are what make a panoramic distinct, matter less for the outline but consistently help tooth identity. Our reading is that blur, ghosts and trough variation create the confusions between neighbouring teeth that occur on real images, and the model learns to resolve them. Metal randomization at its original strength made restorations unrealistically dominant and hurt the outline. These per-factor effects are small (a few Dice points), and we needed three seeds and paired renders to separate them from noise. Unpaired ablations with a single seed would have been misleading here.

The curved-slab comparison makes the same point from the other side. A simulator without slit blur, oblique beams, ghosts or spine shadow, but with the same randomization, transfers as well zero-shot on three real test sets. For transfer, a careful model of the panoramic acquisition is therefore not required; randomizing the image formation is. The rotational model does pay off a little once real labels are added (about 0.01 to 0.03 FDI Dice on DENTEX up to 96 images), perhaps because its blur and overlap patterns are closer to what the network meets on real images. The useful finding for others building such simulators is that effort is better spent first on the image-formation ranges, and only then on the beam geometry.

### Teeth are not the whole story

Retuning the ranges for teeth hurt the canal, on synthetic and real images alike. Different structures want different randomization: strong noise and processing wash out a thin, low-contrast canal that a tooth survives easily. Simulation studies that tune or ablate only on the structure with real labels may be optimising the wrong objective for the rest. Validating each structure, or randomizing per structure, is a natural next step.

### Contact from geometry

A panoramic cannot show 3D contact directly. Ground-truth 2D overlap and the best expert sign carry a moderate signal (AUC about 0.72), while our predicted overlap carries none. A head trained on contact labels computed from CBCT recovers a weak signal (AUC 0.60, confidence interval above 0.5) from the image alone, without a single real contact label. It is not clinically useful at this level, and it is weaker than what real annotations provide. Its value is that it shows the 3D relation leaves a learnable trace in the projection, and that this trace can be learned from simulation. As a pretraining prior it pays off only at the smallest budget (nine real crops); from 44 crops the contact AUC of the two arms is statistically indistinguishable, and real-only training segments the canal better. Our contact definition and CONTACT’s may not coincide: we use labels touching on the canal lumen, CONTACT uses a CBCT-confirmed relation. CONTACT also counts far more contact (74%) than our synthetic population (33%). The threshold analysis rules out the simplest explanation, a looser threshold, but other differences in definition may remain.

### Translation versus simulation

CycleGAN produced the most realistic-looking images, yet segmentation fell far behind randomized simulation whether the renders were translated to look real or the real images to look simulated, and with all three translators. For dense-label tasks this argues against bridging the sim-to-real gap by changing the image after the fact. Changing it inside the simulator keeps the labels correct by construction.

### Limitations

Real-image evaluation covers teeth (DENTEX and Tufts), the mandible (inside the framing crop), and the third molar, canal and contact (CONTACT). The sinus, pulp and incisive canal are evaluated on synthetic data only: we found no publicly released expert panoramic labels for them, and no dental radiologist was available to annotate them for this study. The mandible test is easy in one respect: the mandible fills much of the framed region, so even a trivial prediction scores a Dice of 0.71, and in-domain supervision reaches 0.91. DENTEX tooth polygons are coarse, and Dice rewards learning their style, which favours models trained on DENTEX labels. CONTACT is distributed as crops without patient identifiers, so our validation split may share patients with training, and its official test set appears harder than its training pool. Most results use three seeds, and the seed-to-seed spread is not negligible. The panoramic model we report and use for initialisation is the best of three seeds on DENTEX (0.774 against a mean of 0.755), and the crop model we use is the weakest of three on CONTACT. The DENTEX few-shot experiments were repeated from all three zero-shot models; the crop and contact experiments start from a single crop model, the weakest of three, and vary only the fine-tuning seed. Training schedules were tuned per arm, not per label budget; a per-budget search might shift the crossover points somewhat, and on CONTACT the sim→real result depended on the learning rate. The CycleGAN baselines use the standard architecture (three seeds), without structure-preserving losses. The simulator is monochromatic and ignores the polychromatic spectrum, beam hardening and scatter; the randomized contrast and processing ranges are meant to absorb these differences. Metal streak artefacts present in the CBCT volumes are carried into the renders, which probably explains part of why metal randomization hurt. Away from the focal trough the simulated horizontal and vertical magnifications differ, as in real units, but we did not compare their amounts with a real device. We validated the geometry with a bead phantom only and did not measure realism quantitatively, for example with a reader study. Finally, ToothFairy3 limits the simulation: most volumes do not include the upper jaw, orbits or condyles, the patients bite in an open position rather than on a bite block, and the voxel size (0.3 mm) is coarser than the pixel size of a real panoramic (about 0.1 mm).

## 7. Conclusion

A panoramic simulator over labelled CBCT, with randomization of the image formation, is enough to train a model that segments and numbers teeth on real panoramics from two sources, and segments the mandible, without any real image. With a handful of real images, it matches real-only training on about ten times as many labels, although the advantage disappears once about 100 labelled images are available. Without randomization, simulation does not transfer, while a simpler curved-slab projection with the same randomization transfers as well as the rotational model zero-shot and is only slightly worse after fine-tuning: randomizing the image formation matters more than modelling the acquisition geometry. Neither contrastive pretraining nor a mean teacher on unlabelled real images replaces the simulated labels. The paired ablation shows which parts of the simulation matter, and that the answer differs between structures. Finally, a contact head trained on contact labels computed from CBCT learns a weak, above-chance signal for true third-molar–canal contact without any real contact label. It is weaker than ground-truth 2D overlap or expert signs, and a few dozen real contact labels match it.

## Supplementary material

Supplementary Tables S1–S4 (follow-up experiments on the randomization ranges, the retuned full model, crop-model seeds and the fine-tuning schedule check) are provided in the supplementary file.

## CRediT authorship contribution statement

**Dipesh Tripathi:** Conceptualization, Methodology, Software, Validation, Formal analysis, Investigation, Data curation, Writing – original draft, Writing – review & editing, Visualization. **Kshitiz Dhakal:** Validation, Writing – review & editing.

## Data availability

ToothFairy3, DENTEX, CONTACT and the mandible dataset are publicly available from their providers under their respective licences; the Tufts Dental Database is available from its providers on request. The simulator source code, training and evaluation scripts, configuration files and the fixed data splits are available at https://github.com/ Dipeshtripathi13/panoramic-anatomy-cbct. Trained models, which inherit the non-commercial terms of the training data, are available from the corresponding author on reasonable request.

## Ethics statement

This study is a secondary analysis of existing, de-identified imaging data. No new data were collected from human participants or animals, and the authors had no contact with patients. All data come from published datasets: ToothFairy3 (cone-beam CT), DENTEX (panoramic radiographs), CONTACT (panoramic third-molar crops with CBCT-confirmed labels) and the panoramic mandible dataset of Abdi and Kasaei, which are publicly available under their licences, and the Tufts Dental Database, which was obtained from its providers under a data-use agreement. Ethical approval and consent for the original acquisition of these data are described in the publications of the respective datasets. The data were used only for non-commercial research, in accordance with their licences and agreements; no data are redistributed with this work, and no attempt was made to re-identify any individual.

## Licence of figures showing dataset images

This preprint is distributed under CC BY-NC 4.0. Figures that show images derived from the datasets remain under the licences of their sources: renders of ToothFairy3 volumes (CC BY-SA 4.0), DENTEX panoramics (CC BY 4.0) and CONTACT crops (CC BY-NC 4.0).

## Acknowledgements

Computations were performed on the Lawrence high-performance computing cluster at the University of South Dakota.

## Declaration of generative AI and AI-assisted technologies in the writing process

During the preparation of this work the authors used Claude (Anthropic) to help write and edit the manuscript text and to write analysis, statistics and figure code. After using this tool, the authors reviewed and edited the content as needed and take full responsibility for the content of the publication.

