## Supplementary Tables S1-S4 for "Learning panoramic anatomy from CBCT: simulation and domain randomization for zero- and few-shot segmentation of dental panoramic radiographs"


Section and table references without the prefix S refer to the main text.

Table S1: Follow-up experiments on the randomization ranges (DENTEX test, three seeds, ablation schedule).

| Variant | Teeth Dice | FDI Dice | Numbering | $\Delta$ teeth [min, max] | $\Delta$ numb. |
| --- | --- | --- | --- | --- | --- |
| Reference | $0.734 \pm 0.004$ | $0.569 \pm 0.015$ | $0.911 \pm 0.004$ | – | – |
| Metal off | $0.767 \pm 0.009$ | $0.592 \pm 0.007$ | $0.895 \pm 0.015$ | +0.033 [+0.022, +0.047] | −0.015 |
| Metal ×0.8–1.5 | $0.758 \pm 0.005$ | $0.584 \pm 0.002$ | $0.901 \pm 0.006$ | +0.024 [+0.014, +0.031] | −0.009 |
| Wider image ranges | $0.766 \pm 0.011$ | $0.601 \pm 0.019$ | $0.914 \pm 0.009$ | +0.031 [+0.020, +0.042] | +0.003 |
| Both | $0.779 \pm 0.009$ | $0.599 \pm 0.007$ | $0.894 \pm 0.012$ | +0.044 [+0.036, +0.058] | −0.017 |

Table S2: Full-schedule zero-shot models with the original and the retuned randomization ranges, mean $\pm$ sd over three seeds each (DENTEX test and synthetic test volumes).

| | Original ranges | Retuned ranges |
| --- | --- | --- |
| DENTEX teeth Dice | $0.755 \pm 0.020$ | $0.773 \pm 0.008$ |
| DENTEX FDI Dice | $0.582 \pm 0.019$ | $0.598 \pm 0.013$ |
| DENTEX detection | $0.871 \pm 0.038$ | $0.914 \pm 0.014$ |
| DENTEX numbering | $0.900 \pm 0.001$ | $0.895 \pm 0.016$ |
| Synthetic IAC Dice, left / right | 0.746 / 0.755 | 0.721 / 0.721 |
| Synthetic pulp Dice | 0.669 | 0.655 |
| Synthetic implant Dice | 0.687 | 0.573 |

Table S3: Zero-shot crop models on the CONTACT test set (matched resolution), three seeds each.

| Crop model | Molar Dice | Canal Dice | Canal Dice, group 3 | Canal Dice per seed |
| --- | --- | --- | --- | --- |
| Original ranges | $0.672 \pm 0.058$ | $0.479 \pm 0.039$ | $0.490 \pm 0.036$ | 0.436, 0.510, 0.492 |
| Retuned ranges | $0.662 \pm 0.085$ | $0.397 \pm 0.084$ | $0.399 \pm 0.069$ | 0.424, 0.465, 0.303 |

Table S4: Sensitivity of the sim→real arm to its fine-tuning schedule (test set, mean over three seeds; columns give the fraction of the real training pool). The reported schedules were chosen without the test set (main text, Section 4).

| Data, metric | Sim→real schedule | 1% | 5% | 10% | 25% | 50% | 100% |
|---|---|---|---|---|---|---|---|
| DENTEX, FDI Dice | lr $3 \cdot 10^{-4}$, 40 epochs (reported) | 0.702 | 0.720 | 0.736 | 0.749 | 0.762 | 0.774 |
| | lr $3 \cdot 10^{-4}$, 120 epochs | 0.699 | 0.715 | 0.730 | 0.746 | 0.760 | 0.775 |
| CONTACT, contact AUC | lr $3 \cdot 10^{-4}$, 30 epochs | 0.582 | 0.601 | 0.621 | 0.627 | 0.649 | 0.672 |
| | lr $3 \cdot 10^{-4}$, 90 epochs | 0.582 | 0.603 | 0.622 | 0.633 | 0.655 | 0.668 |
| | lr $10^{-3}$, 90 epochs (reported) | 0.579 | 0.616 | 0.633 | 0.654 | 0.690 | 0.698 |
